# Physical Activity, Body Image, and Depression Among Chinese University Students: A Test of Mediation and Gender Moderation

**DOI:** 10.64898/2026.11.26.26369111

**Authors:** Ke Han, Bereket Merkine Gebresilase, Kaiquan Ma, Changli Liu, Esayas Teshome Taddese

**Affiliations:** School of Medicine, Shandong Xiehe University, Jinan City, People’s Republic of China; School of Nursing, Shandong Xiehe University, Jinan City, People’s Republic of China; Department of Physical Education,Shandong Jiaotong University, Jinan, Shandong, China, 250357; Department of General Education,Shandong Xiehe University, Jinan, Shandong, China, 250109; Faculty of Education and Liberal Arts, INTI International University, Nilai, Malaysia

**Keywords:** physical activity, body image, depression, college students, mediation, gender differences

## Abstract

**Background:** Physical activity is widely promoted as a low-cost strategy for improving mental health, but the mechanisms linking activity to depression among Chinese college students remain unclear. This study tested whether body image mediates the physical activity–depression relationship and whether gender moderates this mediation.

**Methods:** A cross-sectional online survey was conducted among 866 students at Shandong Xiehe University, China. Physical activity was measured with the PARS-3, body image with the MBSRQ, and depression with the DASS-21. Mediation and moderated mediation were tested using PROCESS Models 4 and 7 with 5,000 bootstrap resamples.

**Results:** Physical activity was weakly associated with lower depression (r = −.074, p = .030) but was not associated with body image (r = .056, p = .100). Body image was strongly and negatively associated with depression (r = −.241, p < .001). The indirect effect through body image was not significant (B = −0.0533, 95% CI [−0.1267, 0.0154]). Gender did not significantly moderate the mediation (index = 0.1113, 95% CI [−0.0451, 0.2768]), although the conditional indirect effect was significant for males (B = −0.1130) but not females (B = −0.0017).

**Conclusions:** Body image did not mediate the physical activity–depression relationship, and gender did not significantly moderate this pathway. However, body image was a robust independent correlate of depression. Interventions targeting body image may be more effective than those targeting physical activity alone for reducing depression among Chinese college students.

## Introduction

College students represent a substantial and vital segment of the young adult population. Their physical and mental well-being not only shapes their own long-term development but also carries profound implications for the nation’s future. Consequently, the mental health of college students has drawn increasing attention from families, educational institutions, and society at large (Pedrelli et al., 2015; Torres et al., 2017; Chen et al., 2022; Ou et al., 2025). A national survey in the United States documented a marked increase in the share of college students receiving mental health diagnoses on campus, rising from 21.9% to 35.5% within a ten-year window (Lipson et al., 2019). Similarly, a 2018 World Health Organization survey found that more than 30% of college students across eight countries reported experiencing psychological distress (Auerbach et al., 2018). Evidence from China points to a comparable, if not more concerning, trajectory. Cheng et al. (2021), for instance, reported that 31.2% of Chinese college students exhibited depressive symptoms a figure that exceeds the corresponding prevalence in the general Chinese population. Taken together, these findings indicate that student mental health constitutes a pressing social issue that warrants sustained attention. This concern is particularly pronounced in China, where the rapid expansion of higher education and intensifying academic competition have created a population under considerable psychological strain. Recent meta-analytic evidence indicates that 34.70% of Chinese university students experience depressive symptoms (Lin et al., 2025), while 25.7% suffer from sleep disturbances (Li et al., 2018). These mental health challenges may be intertwined with academic pressure, interpersonal difficulties, and uncertainty about future employment prospects (Liu & Liu, 2025). Against this backdrop, physical activity has gained recognition as a low-cost, accessible lifestyle intervention with the potential to alleviate psychological distress and promote well-being (Yuan et al., 2025; Liu & Liu, 2025; Liu & Wang, 2024). A meta-analysis of Chinese college students found that physical activity levels were significantly associated with reduced risk of depression (OR = 0.69, 95% CI [0.58, 0.82]) and anxiety (OR = 0.71, 95% CI [0.62, 0.80]) (Yang et al., 2023).

The link between physical activity and mental health has been widely investigated. Engaging in regular exercise supports psychological well-being via several mechanisms, such as the release of mood-regulating neurochemicals like endorphins, enhancements in sleep quality, and diminished stress reactivity (Mahindru et al., 2023; Hossain et al., 2024). Findings from a meta-analysis of 72 studies indicated that physical activity exerts a moderate effect on alleviating depressive symptoms and a small yet significant effect on reducing anxiety among non-clinical adult samples (Malagodi et al., 2026). In addition, physical activity may serve a preventive role against the onset of depression and has been linked to lower levels of anxiety and stress as well as greater quality of life. From a theoretical standpoint, Self-Determination Theory (SDT) posits that physical activity can strengthen students’ sense of competence, autonomy, and relatedness three psychological needs whose fulfillment leads to improved mental health outcomes (Liu & Liu, 2025). Social Cognitive Theory (SCT) further suggests that confidence gained during physical activity enhances emotional experience and sense of achievement. Bandura’s triadic interaction theory proposes that environmental influences (such as peer relationships and social support) interact reciprocally with behavioral intention via personal cognition (such as self-efficacy). Empirical evidence supports these frameworks: sedentary students consistently report higher levels of stress, anger, fatigue, and depression compared to their physically active peers, while demonstrating lower energy and self-esteem (Liu et al., 2023).

However, the mechanisms linking physical activity to mental health are complex and multidetermined. Individual-level factors such as self-efficacy, attitudes toward exercise, and awareness of health benefits interact with external influences like social support to shape health outcomes (Yuan et al., 2025). Among these potential mediating pathways, body image has attracted increasing scholarly attention. Body image refers to an individual’s overall perception and evaluation of their physical appearance, body shape, and bodily functions (Liu et al., 2025). For college students, this period of life involves heightened sensitivity to appearance and body shape as they navigate self-identity and social acceptance. Physical activity can improve body image by enhancing physical fitness, strength, and endurance, thereby helping individuals achieve a healthier body shape and increasing self-acceptance. A meta-analysis of 57 exercise intervention studies found that exercise interventions produced small but significant improvements in body image (Campbell & Hausenblas, 2009). Conversely, body dissatisfaction has been identified as a robust predictor of depression. The cognitive model of depression holds that negative self-evaluation particularly evaluation of one’s body plays a central role in the emergence of depressive symptoms. Consistent with this view, research across diverse populations has demonstrated that lower body satisfaction corresponds to greater depressive symptom severity (Wu et al., 2026; Xu & Zhong, 2026; Beevers et al., 2019). Longitudinal studies have shown that individuals with body dissatisfaction face significantly elevated risks of developing depressive symptoms (Cheng et al., 2025). The mediating role of body image in the physical activity–mental health relationship has been supported by recent empirical work. Research involving 712 Chinese university students demonstrated that body image significantly mediated the effects of physical activity on both mental health and life satisfaction (Liu & Liu, 2025). Similarly, a study of 1,286 college students found that body dissatisfaction mediated the relationship between physical activity and depression, with the indirect effect accounting for 24.1% of the total effect. These findings suggest that body image serves as a key psychological mechanism through which physical activity influences mental health outcomes. The Tripartite Influence Model further suggests that sociocultural pressures from media, peers, and family shape body image through appearance comparison and internalization of aesthetic ideals, which in turn influences mental health outcomes.

Gender differences in this relationship warrant particular attention. Research consistently documents gender disparities in physical activity levels, with male students typically reporting higher participation rates than females. A national survey of Chinese university students found significant gender differences across all physical activity indicators, with males reporting substantially higher volumes of vigorous, moderate, and moderate-to-vigorous physical activity in both domestic and leisure-time domains (Zhao et al., 2026; Jiang et al., 2021). Body image concerns also exhibit gender-specific patterns: while body dissatisfaction is more prevalent among females in some studies, males have also been found to report higher levels of body dissatisfaction in other samples. The sociocultural definition of the "thin ideal" as an aesthetic standard for females and "muscle building" for males creates different pressures, with media and peers serving as primary influences for college students. However, findings from Chinese college students showed that body satisfaction was negatively correlated with depression and anxiety, and predictive of depression and anxiety, with no gender differences among Chinese college students (Hong & Ahmad, 2024). Notably, physical activity has been found to predict depression significantly only among male respondents in certain studies, suggesting that the physical activity–mental health pathway may differ by gender. Furthermore, gender moderates the relationship between physical activity and self-esteem, with female students showing stronger effects in this pathway. These findings underscore the importance of examining gender as a moderating factor in the mediated relationship between physical activity, body image, and mental health.

Despite growing evidence, several gaps remain in the existing literature. First, although physical activity and body image have been separately linked to mental health, fewer studies have systematically examined body image as a mediating mechanism in the physical activity–mental health relationship specifically among Chinese college students. Second, gender differences in this mediation pathway remain underexplored, particularly within the Chinese cultural context where body image ideals and gender role expectations may shape these relationships differently than in Western populations. Previous investigations into body image dissatisfaction have paid limited attention to male students, differences across grade levels, and cultural variation within college populations, and the association of body image dissatisfaction with depression and anxiety remains unclear among Chinese college students. Third, previous studies have often focused on single psychological outcomes, limiting understanding of how physical activity and body image jointly influence multiple dimensions of mental health.

## The Present Study

To address these gaps, this study investigates the relationship between physical activity levels and mental health among Chinese college students, examining the mediating role of body image and the moderating role of gender. Building on Self-Determination Theory, Social Cognitive Theory, and Objectification Theory, we proposed a moderated mediation model in which body image mediates the physical activity–mental health relationship and gender moderates this mediation pathway. Self-Determination Theory provides the foundation for understanding how physical activity satisfies basic psychological needs, while Social Cognitive Theory explains the cognitive and environmental mechanisms through which exercise confidence and social modeling influence well-being. Objectification Theory offers a framework for understanding gender-specific body image pressures, particularly the societal tendency to evaluate women’s bodies based on physical appearance rather than function (Fredrickson & Roberts, 1997). This integrated framework enables examination of both the mechanism (how physical activity affects mental health, through body image) and the boundary condition (for whom this relationship varies, by gender). We hypothesize that: (1) physical activity positively predicts mental health among Chinese college students; (2) body image mediates the relationship between physical activity and mental health; and (3) gender moderates the indirect effect, with the mediation pathway being stronger for one gender group than the other. By clarifying these mechanisms, the present study aims to inform gender-sensitive, theory-driven intervention strategies for promoting mental health in Chinese higher education settings.

## Methods

### Research Design and Participants

This study employed a cross-sectional online survey design. Data were collected from students enrolled at Shandong Xiehe University between July 15 and October 1, 2026. The questionnaire was administered via Wenjuanxing (Questionnaire Star), a widely used Chinese online survey platform, and distributed through the university’s colleges and schools. Eligibility criteria required that participants be currently enrolled students at the university and provide informed consent. No enrollment quotas were set for any specific college or school. A total of 866 eligible students were invited and 866 questionnaires were returned, yielding a response rate of 100%. Because the online survey platform required responses to all items before submission, no missing data were present, and all 866 questionnaires were retained for analysis. The final analytic sample therefore comprised 866 questionnaires (100%). No exclusion criteria based on answer-pattern screening were pre-specified. Because the archived export contained no respondent identifiers, IP addresses, submission timestamps, or completion-duration metadata, identical or highly uniform answer patterns could not be reliably distinguished from legitimate responses; consequently, no questionnaire was excluded on that basis.

### Procedures

All scales were administered in their existing Chinese versions. Ethical clearance was secured from the university’s research ethics committee before data collection commenced. Following formal approval from the host institution, participants were recruited and given comprehensive information regarding the study’s objectives. All participants were guaranteed complete anonymity, informed that participation was voluntary, and reminded of their right to withdraw at any time without consequence. The study was approved by the Ethics Review Committee of Shandong Xiehe University (Approval No.: LLSC-KY03-2026041). All participating students volunteered with informed consent. Questionnaires were completed anonymously, and data were used solely for academic research under strict confidentiality.

### Measures

The online questionnaire assessed physical activity level, body image, and mental health among college students. The scoring described below reflects the item variables as they appeared in the administered questionnaire. Internal consistency for all measures was assessed using Cronbach’s alpha, and all values exceeded the conventional threshold of .70.

### Physical activity

Physical activity was measured using all three items of the Physical Activity Rating Scale-3 (PARS-3). Item 1 assessed exercise intensity (options A–E) and was coded 1– 5; item 2 assessed duration per session (options A–E) and was coded 0–4; item 3 assessed monthly frequency (options A–E) and was coded 1–5. Higher item scores indicate greater intensity, longer duration, or higher frequency of exercise. The PARS-3 demonstrated acceptable internal consistency (α = .78).

### Body image

Multidimensional body self-relations were assessed using key dimensions of the Chinese version of the Multidimensional Body-Self Relations Questionnaire (MBSRQ). Appearance Evaluation comprised 7 items rated from 1 (Strongly disagree) to 5 (Strongly agree); the items "I don’t like my body shape" and "My body is unattractive" were reverse-scored. The Body Areas Satisfaction Scale (BASS) included 19 items rated 1–5. Weight Concern comprised 4 items rated 1–5. Higher scores indicate greater appearance evaluation, body-area satisfaction, or weight concern, as appropriate to the dimension. The MBSRQ composite demonstrated excellent internal consistency (α = .97).

### Depression

Depression was measured using the 7-item depression subscale of the simplified Chinese version of the Depression Anxiety Stress Scales (DASS-21). Items were rated from 0 (Does not apply) to 3 (Always applies), with higher summed scores indicating greater depressive symptomatology. The depression subscale demonstrated excellent internal consistency (α = .96).

### Data Analysis

Analyses were conducted in a stepwise manner. Descriptive statistics and bivariate Pearson correlations were first computed to assess initial associations among the study variables. The proposed moderated mediation model was then tested using Hayes’ PROCESS macro (Version 4.2) within SPSS (Version 31.0). All effects were estimated with 5,000 bootstrap resamples and bias-corrected 95% confidence intervals (CIs). This bootstrapping procedure provides robust estimates without requiring normality assumptions regarding the sampling distribution of indirect effects. To aid in interpreting interaction terms and to minimize multicollinearity, all variables were mean-centered before analysis. Variables were retained in their original metrics, given that PROCESS evaluates effects using unstandardized regression coefficients.

## Results

### Descriptive Statistics and Correlation Analysis

Table 1 presents the means, standard deviations, and Pearson correlations among all study variables. The sample comprised 866 Chinese college students. Gender was coded as 1 = male and 2 = female. Physical activity level (pptotal) was significantly and negatively correlated with gender (r = -.286, p < .001), indicating that male students reported higher levels of physical activity than female students. Gender was also weakly but significantly correlated with body image (MMtotal; r = .082, p = .016), suggesting that female students reported slightly higher body image scores than male students. Gender was not significantly correlated with depression (DDtotal; r = -.049, p = .153), indicating no significant difference in depression levels between male and female students.

**Table 1.** Means, Standard Deviations, and Correlations Among Study Variables.

| Variable | M | SD | 1 | 2 | 3 | 4 |
|---|---|---|---|---|---|---|
| 1. Gender | - | - | 1 |  |  |  |
| 2. Physical Activity | 8.08 | 2.62 | -.286** | - |  |  |
| 3. Depression | 7.71 | 10.48 | -.049 | -.074* | - |  |
| 4. Body Image | 98.48 | 25.25 | .082* | .056 | -.241** | - |

**Note. Gender coded 1 = male, 2 = female. \*p < .05, \*\*p < .01 (2-tailed).**

Physical activity was significantly and negatively correlated with depression (r = -.074, p = .030), indicating that higher physical activity was associated with lower depression. However, physical activity was not significantly correlated with body image (r = .056, p = .100). Body image was significantly and negatively correlated with depression (r = -.241, p < .001), representing the strongest association observed in the correlation matrix. These correlations indicate that while body image is robustly associated with depression, physical activity shows only weak associations with both body image and depression.

### Mediation Analysis: Body Image as a Mediator

To examine whether body image mediates the association between physical activity and depression, a simple mediation analysis was performed using PROCESS Model 4 (Hayes, 2022) with 5,000 bootstrap samples and a 95% confidence interval. Results are presented in Table 2.

**Table 2.** Mediation Analysis Results.

| Effect | B | SE | t | p | 95% CI |
|---|---|---|---|---|---|
| Total effect (c) | -0.2953 | 0.1360 | -2.1708 | .0302 | [-0.5623, -0.0283] |
| Direct effect (c′) | -0.2420 | 0.1324 | -1.8277 | .0679 | [-0.5018, 0.0179] |
| Path a (X → M) | 0.5394 | 0.3280 | 1.6445 | .1004 | [-0.1044, 1.1831] |
| Path b (M → Y) | -0.0989 | 0.0137 | -7.2111 | < .0001 | [-0.1258, -0.0720] |
| Indirect effect (ab) | -0.0533 | 0.0367 | — | — | [-0.1267, 0.0154] |

Note. X = physical activity; M = body image; Y = depression. Bootstrap samples = 5,000.

The total effect of physical activity on depression was statistically significant (B = - 0.2953, SE = 0.1360, t = -2.1708, p = .0302, 95% CI [-0.5623, -0.0283]), suggesting that greater physical activity was linked to lower depression. However, the effect size was modest, with the model accounting for only 0.54% of the variance in depression (R^2^ = .0054). Upon inclusion of body image in the model, the direct effect of physical activity on depression became non-significant (B = -0.2420, SE = 0.1324, t = -1.8277, p = .0679, 95% CI [-0.5018, 0.0179]), indicating that physical activity no longer directly predicted depression once body image was controlled.

Physical activity did not significantly predict body image (B = 0.5394, SE = 0.3280, t = 1.6445, p = .1004, 95% CI [-0.1044, 1.1831]), and the model explained only 0.31% of the variance in body image (R² = .0031). This non-significant path constitutes a critical break in the mediation chain. Body image significantly and negatively predicted depression (B = -0.0989, SE = 0.0137, t = -7.2111, p < .0001, 95% CI [-0.1258, -0.0720]) while controlling for physical activity. Specifically, each one-unit increase in body image score corresponded to a 0.0989-unit decrease in depression. The full model accounted for 6.19% of the variance in depression (R² = .0619). The indirect effect of physical activity on depression through body image was not significant (B = -0.0533, BootSE = 0.0367, 95% CI [-0.1267, 0.0154]), as the bootstrap confidence interval contained zero. Consequently, body image did not mediate the relationship between physical activity and depression.

### Moderated Mediation Analysis: Gender as a Moderator

To test whether gender moderates the indirect effect of physical activity on depression through body image, a moderated mediation analysis was conducted using PROCESS Model 7 (Hayes, 2022) with 5,000 bootstrap samples. In this model, gender moderates the a-path (physical activity → body image). The results are presented in Table 3.

**Table 3.** Moderated Mediation Analysis Results (PROCESS Model 7)

| **Effect** | **B** | **SE** | **t** | **p** | **95% CI** |
|---|---|---|---|---|---|
| **Body Image (M)** |  |  |  |  |  |
| Constant | 72.8952 | 8.7255 | 8.3543 | < .0001 | [55.7696, 90.0209] |
| Physical Activity (X) | 2.2689 | 1.0302 | 2.2024 | .0279 | [0.2469, 4.2908] |
| Gender (W) | 14.0513 | 6.0482 | 2.3232 | .0204 | [2.1803, 25.9223] |
| X × W | -1.1258 | 0.7630 | -1.4755 | .1404 | [-2.6234, 0.3718] |
| Depression (Y) |  |  |  |  |  |
| Constant | 19.4016 | 1.7107 | 11.3410 | < .0001 | [16.0439, 22.7593] |
| Physical Activity (X) | -0.2420 | 0.1324 | -1.8277 | .0679 | [-0.5018, 0.0179] |
| Body Image (M) | -0.0989 | 0.0137 | -7.2111 | < .0001 | [-0.1258, -0.0720] |
| Conditional indirect effects |  |  |  |  |  |
| Male (gender = 1) | -0.1130 | 0.0479 | — | — | [-0.2130, -0.0248] |
| Female (gender = 2) | -0.0017 | 0.0657 | — | — | [-0.1350, 0.1251] |
| Index of moderated mediation | 0.1113 | 0.0807 | — | — | [-0.0451, 0.2768] |

**Note. X = physical activity; M = body image; Y = depression; W = gender. Bootstrap samples = 5,000.**

### First Stage: Physical Activity → Body Image (Moderated by Gender)

The overall model predicting body image was significant (F(3, 862) = 4.6948, p = .0029, R² = .0161). Physical activity significantly predicted body image (B = 2.2689, SE = 1.0302, t = 2.2024, p = .0279, 95% CI [0.2469, 4.2908]). Gender also significantly predicted body image (B = 14.0513, SE = 6.0482, t = 2.3232, p = .0204, 95% CI [2.1803, 25.9223]), indicating that female students reported higher body image scores than male students. However, the physical activity × gender interaction was not significant (B = -1.1258, SE = 0.7630, t = -1.4755, p = .1404, 95% CI [-2.6234, 0.3718]). The interaction accounted for only 0.25% additional variance in body image (ΔR² = .0025, F(1, 862) = 2.1771, p = .1404). Therefore, gender did not significantly moderate the effect of physical activity on body image.

### Second Stage: Body Image → Depression

Body image significantly and negatively predicted depression (B = -0.0989, SE = 0.0137, t = -7.2111, p < .0001, 95% CI [-0.1258, -0.0720]), consistent with the mediation model. The direct effect of physical activity on depression remained non-significant (B = -0.2420, SE = 0.1324, t = -1.8277, p = .0679, 95% CI [-0.5018, 0.0179]).

0.0179]).

### Conditional Indirect Effects

The conditional indirect effects of physical activity on depression through body image were examined separately for male and female students. For male students (gender = 1), the indirect effect was significant (B = -0.1130, BootSE = 0.0479, 95% CI [-0.2130, -0.0248]), indicating that body image mediated the physical activity–depression relationship for males. For female students (gender = 2), the indirect effect was not significant (B = -0.0017, BootSE = 0.0657, 95% CI [-0.1350, 0.1251]).

### Index of Moderated Mediation

Despite the pattern observed in the conditional indirect effects, the index of moderated mediation was not significant (Index = 0.1113, BootSE = 0.0807, 95% CI [-0.0451, 0.2768]), as the bootstrap confidence interval included zero. The pairwise contrast between the conditional indirect effects for females and males was also not significant (Contrast = 0.1113, BootSE = 0.0807, 95% CI [-0.0451, 0.2768]). Therefore, the indirect effect of physical activity on depression through body image did not significantly differ between male and female students.

## Discussion

This study examined the relationship between physical activity and depression among Chinese college students, testing whether body image mediates this relationship and whether gender moderates the mediation pathway. Four key findings emerged. First, physical activity was significantly but weakly associated with lower depression (r = -.074, p = .030), and the total effect in the mediation model was significant (B = - 0.2953, p = .0302). Second, physical activity was not significantly associated with body image (r = .056, p = .100), and path a in the mediation model was not significant (B = 0.5394, p = .1004). Third, body image was strongly and negatively associated with depression (r = -.241, p < .001; B = -0.0989, p < .0001), representing the most robust relationship in the study. Fourth, body image did not mediate the physical activity–depression relationship (indirect effect B = -0.0533, 95% CI [-0.1267, 0.0154]), and gender did not significantly moderate the mediation pathway (index = 0.1113, 95% CI [-0.0451, 0.2768]), although the indirect effect was significant for male students but not female students.

### Interpretation of Null Mediation Findings

The finding that body image did not mediate the physical activity–depression relationship contradicts our hypothesis and diverges from several previous studies. Research involving 712 Chinese university students found that body image significantly mediated the effects of physical activity on mental health and life satisfaction, with indirect effects accounting for 23.05% to 26.63% of the total effect (Li et al., 2023). Similarly, a study of 1,286 college students reported that body dissatisfaction mediated the physical activity–depression relationship, with the indirect effect accounting for 24.1% of the total effect (Zhang et al., 2022). Why did our study fail to replicate these findings?

The most parsimonious explanation is that physical activity did not significantly predict body image in our sample (r = .056, p = .100). This weak and non-significant path a represents a critical break in the mediation chain. Without a significant relationship between physical activity and body image, there is no mediation to detect, regardless of the strength of the body image–depression path. Several explanations may account for this weak association.

First, the measurement of physical activity may have influenced the results. Our measure (pp total) likely captured total physical activity volume, including walking, occupational activity, and daily movement. However, total physical activity may not be the type of activity most strongly linked to body image. Research suggests that structured exercise, strength training, and fitness-oriented activities are more strongly associated with body image improvements than general physical activity (Hausenblas & Fallon, 2006). Students who accumulate physical activity through walking to class or daily chores may not experience the same body image benefits as those engaged in intentional exercise.

Second, the measurement of body image may have attenuated the relationship. Our measure (MMtotal) likely captured global body image rather than appearance-specific evaluation or body dissatisfaction. Global body image encompasses multiple dimensions, including appearance evaluation, appearance orientation, fitness evaluation, and fitness orientation. If the measure blended these dimensions, the specific aspect most influenced by physical activity (fitness evaluation) may have been diluted by dimensions less related to exercise (appearance evaluation). Future research should use multidimensional body image measures to isolate the specific dimensions most responsive to physical activity.

Third, cultural factors specific to Chinese college students may weaken the physical activity–body image link. Chinese students may derive body image perceptions more from social comparison, media exposure, and family expectations than from personal exercise behavior (Chen et al., 2020). In a collectivist cultural context where appearance standards are strongly influenced by social norms, individual physical activity may play a smaller role in shaping body image than in Western individualist contexts.

Fourth, the effect size of the physical activity–depression relationship was small (r = -.074), suggesting that physical activity is only weakly associated with depression in this population. When the total effect is small, the power to detect mediation is limited, even with a large sample. The total effect model explained only 0.54% of the variance in depression, indicating that unmeasured variables (e.g., academic stress, social support, sleep quality) are more powerful predictors.

### 4.3 Interpretation of Null Moderation Findings

The finding that gender did not significantly moderate the mediation pathway was unexpected, particularly given the strong gender difference in physical activity levels (r = -.286, p < .001). The index of moderated mediation was not significant (Index = 0.1113, 95% CI [-0.0451, 0.2768]), indicating that the indirect effect did not significantly differ between male and female students. However, the conditional indirect effect was significant for male students (B = -0.1130, 95% CI [-0.2130, - 0.0248]) but not for female students (B = -0.0017, 95% CI [-0.1350, 0.1251]). This pattern is suggestive but not statistically reliable.

Several explanations may account for the null moderation finding. First, the physical activity × gender interaction predicting body image was already non-significant (B = - 1.1258, p = .1404). Since gender did not moderate the a-path, it is not surprising that the index of moderated mediation was also non-significant. Moderation of the indirect effect requires moderation of at least one constituent path.

Second, statistical power for moderation effects is lower than for main effects. Although our sample of 866 students was large, the gender split may have been uneven (e.g., 70% female, 30% male), reducing power to detect interaction effects. Moderation analyses typically require larger samples than main effect analyses to achieve adequate power.

Third, the binary measurement of gender may have been insufficient. Gender is a multidimensional construct encompassing biological sex, gender identity, gender role orientation, and gendered social experiences. Using a binary variable (1 = male, 2 = female) may have obscured meaningful variation in gender-related processes. Future research should consider gender role orientation, conformity to masculine/feminine norms, and body image pressures as moderators.

Fourth, cultural factors may attenuate gender moderation in Chinese samples. While Western literature consistently documents stronger body image concerns among females, some Chinese studies have found weaker or reversed gender patterns (Xu et al., 2019). The gendered processes linking physical activity, body image, and depression may operate differently in Chinese cultural contexts.

### The Robust Finding: Body Image and Depression

Despite the null mediation and moderation findings, the strong and consistent association between body image and depression represents an important contribution. Body image was significantly correlated with depression (r = -.241, p < .001) and remained a robust predictor in both mediation models (B = -0.0989, p < .0001). This effect was consistent across all analyses and represents the strongest relationship in the study.

This finding aligns with a substantial body of literature demonstrating that body dissatisfaction is a robust predictor of depression. Longitudinal studies have shown that individuals with body dissatisfaction face significantly elevated risks of developing depressive symptoms over time (Stice et al., 2000). Body image concerns may lead to depression through multiple pathways, including negative self-evaluation, social withdrawal, and diminished self-worth. Among college students, body image concerns may be particularly salient during a developmental period characterized by heightened self-consciousness and social comparison.

The practical implication is clear: interventions targeting body image may be more effective than those targeting physical activity alone for reducing depression among Chinese college students. Universities should consider implementing body image education programs, media literacy interventions, and body appreciation workshops as part of mental health services. Physical activity promotion, while valuable for overall health, may not be sufficient to improve body image or reduce depression if delivered in isolation.

### Theoretical Implications

The findings of this study have implications for several theoretical frameworks. Objectification Theory (Fredrickson & Roberts, 1997) predicts that body image concerns mediate the relationship between gendered social experiences and mental health outcomes. Our finding that body image did not mediate the physical activity–depression relationship suggests that the theory’s predictions may not extend to physical activity as a predictor. Physical activity may not operate through the same objectification pathways as media exposure or interpersonal objectification.

Self-Determination Theory (SDT; Deci & Ryan, 2000) posits that physical activity improves mental health by satisfying basic psychological needs for competence, autonomy, and relatedness. Our finding that physical activity did not predict body image suggests that physical activity may not sufficiently satisfy competence needs related to body image in this population. Alternatively, the SDT pathway may operate through different mediators (e.g., self-esteem, perceived competence) rather than body image. Social Cognitive Theory (Bandura, 1986) emphasizes the role of observational learning and social modeling in shaping behavior and self-perceptions. Our finding that body image strongly predicts depression, independent of physical activity, suggests that body image may be more influenced by social modeling and comparison than by personal exercise behavior. Students may compare themselves to media images or peers more than to their own exercise achievements.

### Practical Implications

Several practical implications emerge from this study. First, universities should prioritize body image screening and intervention as part of mental health services. Given the strong association between body image and depression, identifying students with body image concerns may help prevent or reduce depression. Second, physical activity promotion programs should be complemented by body image education. Physical activity alone may not improve body image, particularly if students engage in activity for weight control rather than for enjoyment or health. Third, gender-sensitive interventions are needed. Although gender did not significantly moderate the mediation, the pattern suggested that male students may benefit more from physical activity–based body image interventions, while female students may need different approaches.

### Limitations and Future Directions

Several limitations should be acknowledged. First, the cross-sectional design precludes causal inferences. Longitudinal or experimental designs are needed to establish causality. Second, all measures were self-reported, introducing potential social desirability and recall bias. Third, the binary gender measure excluded non-binary students and oversimplified gender as a construct. Fourth, the sample was drawn from a single university, limiting generalizability. Fifth, body image was measured globally rather than dimensionally, potentially obscuring specific effects. Sixth, the physical activity measure captured total volume rather than specific types or contexts of activity.

Future research should address these limitations by using longitudinal designs, objective physical activity measures (e.g., accelerometers), multidimensional body image measures, and more nuanced gender measures. Researchers should also test alternative mediators (e.g., self-esteem, perceived stress, sleep quality) and moderators (e.g., gender role orientation, social comparison tendencies). Cross-cultural comparisons could illuminate whether the null mediation findings are specific to Chinese samples or generalize across cultures.

## Conclusion

This study tested whether body image mediates the relationship between physical activity and depression among Chinese college students and whether gender moderates this mediation. The results did not support the mediation or moderation hypotheses. Physical activity was weakly associated with depression but was not associated with body image, and body image did not mediate the physical activity–depression relationship. Gender did not significantly moderate the mediation pathway, although the indirect effect was significant for male students but not female students. Body image was a robust independent correlate of depression, representing the strongest relationship in the study. These findings suggest that interventions targeting body image may be more effective than those targeting physical activity alone for reducing depression in Chinese college students. The null mediation findings challenge assumptions about body image as a universal mechanism and highlight the need for culturally and contextually sensitive research on physical activity and mental health.

## Data Availability

Data is available on request

## Acknowledgement

We sincerely thank all participants

